# Non-Sugar Sweetener Front-of-Package Labels and Parents’ Food and Beverage Selections for Children: A Randomized Clinical Trial

**DOI:** 10.64898/2026.12.21.26371157

**Authors:** Mariana F. Grilo, Carmen E. Prestemon, Lindsey Smith Taillie, Maria Fernanda Eberle, William H. Dietz, Uriyoán Colón-Ramos, Gabby Headrick, Aline D’Angelo Campos, Ana Clara Duran, Allison C. Sylvetsky

## Abstract

**IMPORTANCE:** Non-sugar sweeteners (NSS) are increasingly common in foods and beverages consumed by children, but Brazil’s front-of-package nutrition labeling (FOPL) system does not include an NSS FOPL.

**OBJECTIVE:** To assess the effects of a child-directed NSS warning and an NSS disclosure label on parents’ food and beverage selections for their children.

**DESIGN:** This 3-arm randomized clinical trial was conducted from February to July 2026.

**SETTING:** A simulated online grocery store.

**PARTICIPANTS:** A national sample of parents of children aged 2 to 11 years in Brazil.

**INTERVENTIONS:** Participants were randomized to no NSS FOPL (control), a child-directed NSS warning (“contains sweeteners, not recommended for children”), or an NSS disclosure (“contains sweeteners”) and shopped for their child from a shopping list.

**MAIN OUTCOMES AND MEASURES:** The primary outcome was the percentage of selected products that were unsweetened or low in added sugars (below the added-sugar FOPL threshold). Secondary outcomes were percentages of products containing NSS and high in added sugars, containing NSS, and high in added sugars.

**RESULTS:** Of 1831 participants randomized, 1307 were analyzed (1083 [82.9%] aged 20-39 years; 843 [64.5%] female, 460 [35.2%] male; 720 [55.1%] Black, 565 [43.2%] White); 7469 products were selected. The percentage of unsweetened or low–added-sugar products was 38.9% in the control arm, 39.2% in the child-directed warning arm (difference, 0.2 percentage points; 95% CI, −3.2 to 3.7), and 39.5% in the NSS disclosure arm (difference, 0.5 percentage points; 95% CI, −3.0 to 4.0). The child-directed warning reduced selection of NSS-containing products compared with control (12.5% vs 15.1%; difference, −2.6 percentage points; 95% CI, −4.8 to −0.3), while the NSS disclosure did not (13.1% vs 15.1%; difference, −2.0 percentage points; 95% CI, −4.3 to 0.3). Selection of products high in added sugars did not differ across arms.

**CONCLUSIONS AND RELEVANCE:** In this randomized clinical trial, NSS FOPLs did not increase selection of unsweetened or low–added-sugar products. In exploratory secondary analyses, the child-directed warning reduced selection of NSS-containing products without increasing selection of products high in added sugars. These findings can inform Brazil’s labeling regulation.

**TRIAL REGISTRATION:** ClinicalTrials.gov Identifier: NCT07249008; https://clinicaltrials.gov/study/NCT07249008.

**Key Points:** *Question:* Do front-of-package labels (FOPL) disclosing non-sugar sweeteners (NSS) change parents’ food and beverage selections for their children?

*Findings:* In this randomized clinical trial of 1307 parents in a simulated online store in Brazil, neither NSS label changed selection of unsweetened or low–added-sugar products. In secondary analyses, a child-directed warning (“contains sweeteners, not recommended for children”) reduced selection of NSS-containing products by 2.6 percentage points vs no label, without increasing selection of high–added-sugar products; the NSS disclosure had no significant effect.

*Meaning:* NSS labels did not increase selection of unsweetened or low–added-sugar products, but a child-directed warning may reduce selection of NSS-containing products and warrants further evaluation.

## Introduction

Front-of-package labeling (FOPL) is increasingly used to make the nutritional composition of packaged foods more transparent.^1^ Most FOPL systems flag products high in nutrients of concern, such as added sugars, sodium, and saturated fat. Some FOPL systems now also disclose non-sugar sweeteners (NSS, such as sucralose, aspartame, and steviol glycosides). Since 2020, Mexico has required products containing NSS to display a warning that NSS are not recommended for children,^2^ which has been associated with greater awareness of NSS and lower perceived healthfulness of these products among Mexican adults.^3^ Brazil’s FOPL system, which was implemented in 2022, includes products high in added sugars, sodium, or saturated fat, but does not disclose the presence of NSS.^4^ In 2025, the Brazilian national regulatory agency (Anvisa) opened public consultations to revise nutrition labeling.^5^

NSS are widely used as substitutes for added sugars, and their use in packaged foods has increased globally.^6,7^ In Brazil, 1 in 5 people aged 10 years or older consumed NSS in 2017-2018.^8^ In 2023, the World Health Organization recommended against using NSS for weight control or disease prevention.^9^ However, parents often have difficulty identifying NSS in products and express concern about their use by children.^10–12^ FOPL systems that flag added sugars but not NSS may encourage substitution toward NSS-containing products, which is concerning given the uncertainty about their metabolic and health effects, particularly among children.^9,13^ In an online randomized experiment in the US and a laboratory experiment in Australia, viewing NSS FOPLs along with FOPLs for added sugars prevented this substitution,^14,15^ and a randomized trial among Chilean parents demonstrated that viewing both a child-directed NSS warning and an NSS disclosure reduced the selection of NSS-containing products.^16^ However, evidence is lacking from realistic shopping environments, where labels compete with prices, brands, and existing FOPLs, and from countries with an added sugar FOPL, such as Brazil.

This study aimed to assess whether 2 NSS FOPL formats, a child-directed warning based on the Mexican label and an NSS disclosure label with a magnifying glass based on Brazil’s existing FOPL system’s visual identity, changed parents’ selections of foods and beverages for their children, compared with no NSS label, in a simulated online grocery store in Brazil.

## Methods

### Trial Design and Oversight

This 3-arm, parallel-group randomized clinical trial was approved by the Research Ethics Committee of the University of Campinas (CAAE 82390824.0.0000.5404) and determined exempt by the Institutional Review Board of the George Washington University (NCR246060). Participants provided electronic informed consent before the baseline survey. The trial was registered at ClinicalTrials.gov (NCT07249008) on September 15, 2025, before recruitment; the statistical analysis plan and registered protocol are provided in Supplement 1. The study followed the Consolidated Standards of Reporting Trials (CONSORT) reporting guideline.^17^

### Participants

Participants were recruited through the Cint online panel in 2 phases (February-March and June-July 2026; recruitment ended once the target sample size was reached), after a pilot in October-November 2025. Quotas were applied for education, region, and race to approximate the 2022 Brazilian Census.^18^ Eligible participants were aged 20 years or older, living in Brazil, the parent or guardian of a child aged 2 to 11 years, and reported being responsible for at least half of their household’s grocery shopping. Participants completed an eligibility screening and a baseline survey (sociodemographic characteristics, height, weight, and child age) before accessing the store. Participants reporting a child outside the eligible age range were excluded at analysis (n = 60). Participants self-reported their sex and race, the latter using the Brazilian Census categories (amarela [Asian], preta [Black], indígena [Indigenous], parda [mixed race], and branca [White]); preta and parda were combined as Black, as is standard in Brazil.^18^ Race was collected to apply the recruitment quotas and for moderation analysis. Panel partners compensated participants according to survey length; amounts were not available to the research team.

### Randomization and Interventions

After the baseline survey, the Gorilla Experiment Builder platform^19^ randomized participants 1:1:1 to the 3 arms using a balanced randomizer; assignment was generated and concealed by the platform, without investigator involvement. The trial was open label, but participants were not informed of the study arms or the study’s focus on NSS. In all arms, all FOPLs, including the NSS FOPLs, were displayed below the product image. Products exceeding the regulatory thresholds displayed the Brazilian FOPL for added sugars (≥15 g per 100 g of food or ≥7.5 g per 100 mL of beverage), sodium (≥600 mg per 100 g or ≥300 mg per 100 mL), and saturated fat (≥6 g per 100 g or ≥3 g per 100 mL). In the intervention arms, products containing NSS also displayed either a child-directed warning (“contém edulcorantes, não recomendado para crianças” [contains sweeteners, not recommended for children]) in a square format adapted from the rectangular Mexican label, or an NSS disclosure (“contém edulcorantes” [contains sweeteners]) containing the Brazilian FOPL system’s magnifying-glass icon (Figure 1). The development of both NSS FOPL formats was informed by focus groups with Brazilian parents.^12^

**Figure 1.**
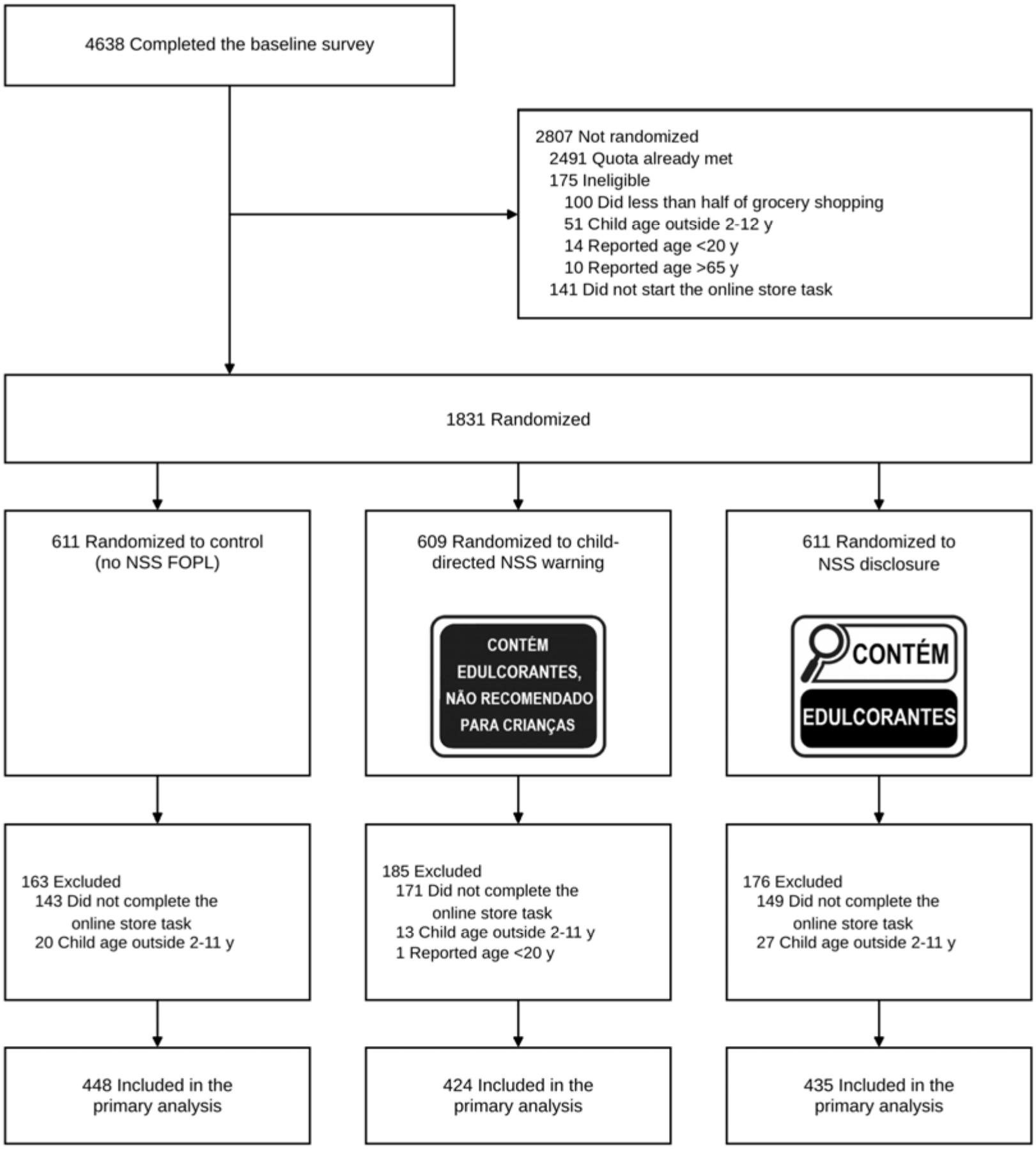
Flow of Participants in the Trial and Non-Sugar Sweetener Front-of-Package Labels Tested. The child-directed NSS warning reads “contém edulcorantes, não recomendado para crianças” (contains sweeteners, not recommended for children); the NSS disclosure label, which uses the magnifying-glass icon of the Brazilian FOPL, reads “contém edulcorantes” (contains sweeteners). Eligibility was determined from baseline survey responses; individuals with more than 1 reason for ineligibility were counted once. FOPL indicates front-of-package label; NSS, non-sugar sweeteners.

### Simulated Online Grocery Store

The store was built on the Gorilla platform and based on Lola, a simulated online grocery store developed at the University of North Carolina at Chapel Hill.^20,21^ Products, prices, and images were obtained by web scraping in 2020 from the online store of Pão de Açúcar, a large Brazilian supermarket chain.^22^ Prices were adjusted for inflation to May 2025 (IPCA, food at home).^23^ Nutrient and ingredient data were checked against the Mintel Global New Products Database by barcode.^24^ Participants were given a shopping list and asked to select items for their child to consume over the course of a day: 1 yogurt, 1 granola or breakfast cereal, 1 cereal bar, and 3 beverages (breakfast, lunch, and dinner). These categories are major sources of NSS in Brazil^6,8^ and include NSS-sweetened, sugar-sweetened, and unsweetened (or low–added-sugar) options. Participants had a budget of R$72.25, corresponding to the 75th percentile of the estimated cost of the 6-item basket, and could not check out until 6 items were selected within this budget.

A post-shopping survey assessed whether selections resembled usual purchases for the child, self-reported frequency of tabletop NSS use and of consumption of NSS-containing packaged products by the parent and the child in the past month, whether the parent and the child had diabetes, and whether the parent was trying to lose weight or reduce sugar intake.

### Outcomes

Outcomes were defined at the product level: each unique product in the cart at checkout (counted once regardless of units) was coded as meeting or not meeting each definition. Products were classified as containing NSS if their ingredient list included at least 1 NSS, identified using Codex Alimentarius terminology^25^ complemented by synonyms, International Numbering System codes, and common spelling variations (eg, sucralose, steviol glycosides, and polyols). Added sugars were identified from ingredient lists (eg, sugar, syrups, honey); products high in added sugars were those displaying the added-sugar FOPL. For products whose ingredient list was not available in the store, the investigators classified NSS and added sugars from the product name and the usual formulation of that product type (eg, plain water, 100% juice, and plain milk as unsweetened).

The primary outcome was the selection of products without NSS or added sugars or, for granola and cereal bars, without NSS and low in added sugars (ie, without the Brazilian added-sugar FOPL). Secondary outcomes were (1) selection of products that both contained NSS and were high in added sugars (ie, displayed the added-sugar FOPL), (2) selection of products containing NSS (regardless of sugar content), and (3) selection of products high in added sugars (ie, displaying the added-sugar FOPL, regardless of NSS presence). Because the intervention consisted of labels in a simulated store, adverse events were not assessed; a potential unintended effect, greater selection of products high in added sugars, was assessed as a secondary outcome.

### Statistical Analysis

The target sample size of 1068 participants (356 per arm) provided 80% power to detect a Cohen h of 0.21 for the primary outcome at α = .05, based on a previous trial.^14^ This target was set at trial registration and replaced the provisional sample size of 2400 participants in the initial analysis plan. Analyses included eligible randomized participants who completed the shopping task, analyzed in their assigned arm (modified intention-to-treat). Each outcome was modeled using product-level logistic regression with study arm as the independent variable and standard errors clustered by participant. Predicted percentages and percentage-point differences between each pair of arms were estimated as marginal predictions, with 95% CIs from the delta method. Models were unadjusted because baseline characteristics were balanced. There were no interim analyses. Tests were 2-sided with α = .05, without adjustment for multiple comparisons; therefore, secondary outcomes should be interpreted as exploratory. Prespecified analyses included sensitivity analyses excluding the fastest 2% of shoppers, the 2% with the lowest basket cost, and participants for whom fewer than half of selected products matched the shopping list, as well as moderation by parent age, sex, race, education, body mass index, diabetes, and self-reported NSS consumption (Wald tests for interaction terms).

Post hoc analyses included stratification by product type (foods and beverages); sensitivity analyses adjusting for sociodemographic characteristics, restricting to participants doing more than half of the grocery shopping or to products matching the shopping list, or weighting for noncompletion (inverse probability weighting); and moderation by whether the parent was trying to lose weight. An additional post hoc outcome was selection of products without NSS but with added sugars below the FOPL threshold.

Analyses were performed in Stata/SE, version 19.5 (StataCorp).

The analysis deviated from the trial registration in 4 ways. First, participants doing about half of their household grocery shopping were retained (the registration specified more than half) because they share responsibility for food purchases. Second, for granola and cereal bars, the registered threshold of 10 g of added sugars per 100 g was replaced by the regulatory threshold (15 g per 100 g) to align with Brazil’s FOPL regulation; the same threshold was used for the secondary outcomes. Third, the registration specified children aged 2 to 12 years, but, consistent with the statistical analysis plan and with the focus groups that informed the label designs (parents of children aged 2 to 11 years),^12^ the survey asked about children aged 2 to 11 years. Fourth, the registered secondary outcome (products both containing NSS and high in added sugars) was also analyzed by component, NSS-containing products and products high in added sugars, because the registered secondary hypotheses referred to NSS-containing products.

## Results

Of 4638 individuals who completed the baseline survey, 2491 were excluded because their quota had been met, 175 were ineligible, and 141 did not start the store task; 1831 were randomized, and 463 (25.3%) did not complete the shopping task (control, 143 of 611 [23.4%]; child-directed NSS warning, 171 of 609 [28.1%]; NSS disclosure, 149 of 611 [24.4%]; *P* = .14). After excluding 61 ineligible participants, 1307 were analyzed (448 control, 424 child-directed NSS warning, 435 NSS disclosure) (Figure 1). Participants were mostly female (843 [64.5%]; 460 [35.2%] male and 3 [0.2%] nonbinary) and aged 20 to 39 years (1083 [82.9%]); 22 (1.7%) identified as Asian or Indigenous, 720 (55.1%) as Black, and 565 (43.2%) as White, and 593 (45.4%) had a high school education or less. The distributions of region and race approximated the 2022 Census, but participants had higher educational attainment than the Brazilian population (college degree, 33% vs 18% of adults aged 25 years or older).^18^ Most parents (1001 [77.1%]) and children (838 [64.7%]) consumed NSS at least weekly. Participant characteristics were similar across arms (Table 1). Participants selected 7469 products, of which 76.2% were foods. Most (1166 of 1305 [89.3%]) agreed that their selections resembled usual purchases.

**Table 1.** Characteristics of Participants by Study Arm.

| **Characteristic** | **Total (n = 1307)** | **Control (n = 448)** | **Child-directed NSS warning (n = 424)** | **NSS disclosure (n = 435)** |
|---|---|---|---|---|
| **Age of parent (years)** |  |  |  |  |
| 20-29 | 533 (40.8) | 184 (41.1) | 181 (42.7) | 168 (38.6) |
| 30-39 | 550 (42.1) | 183 (40.8) | 174 (41.0) | 193 (44.4) |
| 40-49 | 182 (13.9) | 70 (15.6) | 47 (11.1) | 65 (14.9) |
| ≥50 | 42 (3.2) | 11 (2.5) | 22 (5.2) | 9 (2.1) |
| **Sex** |  |  |  |  |
| Female | 843 (64.5) | 301 (67.2) | 258 (61.0) | 284 (65.3) |
| Male | 460 (35.2) | 146 (32.6) | 163 (38.5) | 151 (34.7) |
| Nonbinary | 3 (0.2) | 1 (0.2) | 2 (0.5) | 0 (0.0) |
| **Race** |  |  |  |  |
| Black (preta or parda) | 720 (55.1) | 242 (54.0) | 229 (54.0) | 249 (57.2) |
| White | 565 (43.2) | 200 (44.6) | 184 (43.4) | 181 (41.6) |
| Other (Asian or Indigenous) | 22 (1.7) | 6 (1.3) | 11 (2.6) | 5 (1.1) |
| **Region** |  |  |  |  |
| North | 112 (8.6) | 37 (8.3) | 42 (9.9) | 33 (7.6) |
| Northeast | 317 (24.3) | 106 (23.7) | 96 (22.6) | 115 (26.4) |
| Center-West | 129 (9.9) | 41 (9.2) | 46 (10.8) | 42 (9.7) |
| Southeast | 540 (41.3) | 183 (40.8) | 176 (41.5) | 181 (41.6) |
| South | 209 (16.0) | 81 (18.1) | 64 (15.1) | 64 (14.7) |
| **Education** |  |  |  |  |
| High school or less | 593 (45.4) | 214 (47.8) | 192 (45.3) | 187 (43.0) |
| Technical education or college | 555 (42.5) | 168 (37.5) | 186 (43.9) | 201 (46.2) |
| Postgraduate | 159 (12.2) | 66 (14.7) | 46 (10.8) | 47 (10.8) |
| **Monthly household income** |  |  |  |  |
| ≤ R\$2,200 | 178 (13.6) | 59 (13.2) | 46 (10.8) | 73 (16.8) |
| R\$2,200–5,500 | 429 (32.8) | 149 (33.3) | 149 (35.1) | 131 (30.1) |
| R\$5,500–11,000 | 390 (29.8) | 138 (30.8) | 133 (31.4) | 119 (27.4) |
| R\$11,000–22,000 | 211 (16.1) | 71 (15.8) | 66 (15.6) | 74 (17.0) |
| > R\$22,000 | 99 (7.6) | 31 (6.9) | 30 (7.1) | 38 (8.7) |
| **Share of household grocery shopping** |  |  |  |  |
| About half | 194 (14.8) | 63 (14.1) | 68 (16.0) | 63 (14.5) |
| More than half | 323 (24.7) | 106 (23.7) | 114 (26.9) | 103 (23.7) |
| All | 790 (60.4) | 279 (62.3) | 242 (57.1) | 269 (61.8) |
| **BMI category** |  |  |  |  |
| Underweight | 29 (2.2) | 11 (2.5) | 10 (2.4) | 8 (1.9) |
| Healthy weight | 579 (44.7) | 212 (47.4) | 175 (41.8) | 192 (44.7) |
| Overweight | 435 (33.6) | 146 (32.7) | 145 (34.6) | 144 (33.5) |
| Obesity | 253 (19.5) | 78 (17.4) | 89 (21.2) | 86 (20.0) |
| **Age of child (years)** |  |  |  |  |
| 2-5 | 422 (38.9) | 142 (38.3) | 129 (36.4) | 151 (41.9) |
| 6-11 | 663 (61.1) | 229 (61.7) | 225 (63.6) | 209 (58.1) |
| **Parent has diabetes□** |  |  |  |  |
| Yes | 91 (7.0) | 31 (7.0) | 33 (7.8) | 27 (6.2) |
| **Child has diabetes□** |  |  |  |  |
| Yes | 21 (1.6) | 6 (1.4) | 4 (1.0) | 11 (2.5) |
| **Trying to lose weight□** |  |  |  |  |
| Yes | 807 (62.1) | 274 (61.6) | 258 (61.1) | 275 (63.7) |
| **Trying to reduce sugar intake□** |  |  |  |  |
| Yes | 1088 (83.8) | 380 (85.4) | 341 (81.0) | 367 (85.0) |
| **Parent uses NSS at least weekly□** |  |  |  |  |
| Yes | 1001 (77.1) | 341 (76.6) | 325 (77.0) | 335 (77.5) |
| **Child uses NSS at least weekly□** |  |  |  |  |
| Yes | 838 (64.7) | 275 (62.1) | 277 (65.8) | 286 (66.2) |

Data are presented as No. (%) of participants. Percentages are based on participants with nonmissing data; data were missing for sex (n = 1), BMI (n = 11), child age (n = 222), and post-shopping survey items (n = 8-11). Abbreviations: BMI, body mass index; FOPL, front-of-package label; NSS, non-sugar sweeteners. □Measured in the post-shopping survey, after exposure to the labels.

### Primary Outcome

The percentage of unsweetened or low–added-sugar products selected did not differ between the control (38.9%), child-directed NSS warning (39.2%; difference vs control, 0.2 percentage points; 95% CI, −3.2 to 3.7; *P* = .89), and NSS disclosure (39.5%; difference vs control, 0.5 percentage points; 95% CI, −3.0 to 4.0; *P* = .77) arms (Table 2 and Figure 2).

**Figure 2.**
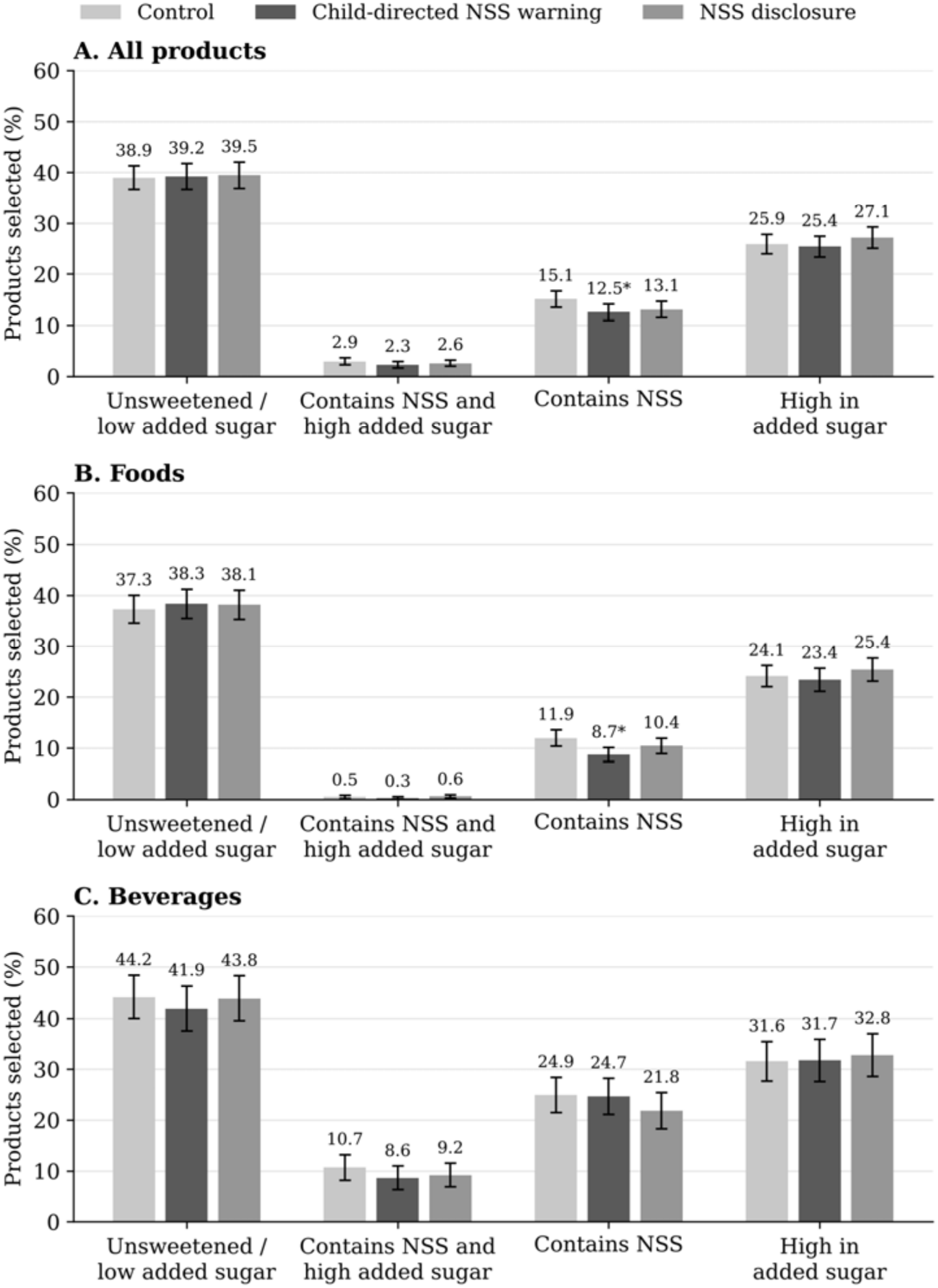
Predicted Percentage of Products Selected by Study Arm. A, All products. B, Foods. C, Beverages. Error bars indicate 95% CIs. Asterisks indicate *P* < .05 compared with control. NSS indicates non-sugar sweeteners; FOPL, front-of-package label.

**Table 2.** Predicted Percentage of Products Selected by Study Arm and Differences Between Arms.

| **Outcome** | **Control,<br>% (95% CI)** | **Child-directed NSS warning, % (95% CI)** | **NSS disclosure label, % (95% CI)** | **Child-directed vs<br>control, pp (95% CI)** | **Disclosure vs<br>control, pp (95% CI)** | **Child-directed vs<br>disclosure, pp (95% CI)** |
|---|---|---|---|---|---|---|
| **Primary outcome** |  |  |  |  |  |  |
| Unsweetened or low in added sugar | 38.9<br>(36.6-41.3) | 39.2<br>(36.6-41.7) | 39.5<br>(36.9-42.0) | 0.2 (−3.2 to 3.7)<br>P = .89 | 0.5 (−3.0 to 4.0)<br>P = .77 | −0.3 (−3.9 to 3.4)<br>P = .89 |
| **Secondary outcomes** |  |  |  |  |  |  |
| Contains NSS and high in added sugar | 2.9<br>(2.3-3.6) | 2.3<br>(1.7-2.9) | 2.6<br>(2.0-3.2) | −0.7 (−1.6 to 0.2)<br>P = .15 | −0.4 (−1.3 to 0.5)<br>P = .43 | −0.3 (−1.2 to 0.6)<br>P = .49 |
| Contains NSS | 15.1<br>(13.5-16.7) | 12.5<br>(11.0-14.1) | 13.1<br>(11.4-14.7) | −2.6 (−4.8 to −0.3)<br>P = .03 | −2.0 (−4.3 to 0.3)<br>P = .08 | −0.5 (−2.8 to 1.7)<br>P = .65 |
| High in added sugar | 25.9<br>(23.9-27.8) | 25.4<br>(23.3-27.4) | 27.1<br>(25.0-29.2) | −0.5 (−3.3 to 2.3)<br>P = .72 | 1.2 (−1.6 to 4.1)<br>P = .40 | −1.7 (−4.7 to 1.2)<br>P = .25 |

Data are from product-level logistic regression models with study arm as the independent variable and standard errors clustered by participant (1307 participants; 7469 products). Abbreviations: FOPL, front-of-package label; NSS, non-sugar sweeteners; pp, percentage points.

### Secondary Outcomes

Viewing the child-directed NSS warning reduced parents’ selection of NSS-containing products compared with control (12.5% vs 15.1%; −2.6 percentage points; 95% CI, −4.8 to −0.3; *P* = .03), an effect observed for foods but not beverages, while viewing the NSS disclosure did not (13.1% vs 15.1%; −2.0 percentage points; 95% CI, −4.3 to 0.3; *P* = .08). Selection of NSS-containing products did not differ between the 2 NSS FOPLs (−0.5 percentage points; 95% CI, −2.8 to 1.7; *P* = .65). Selection of products high in added sugars (25.4%-27.1%) and of products both containing NSS and high in added sugars (2.3%-2.9%) did not differ across arms. In a post hoc analysis, the child-directed NSS warning increased selection of products without NSS but with added sugars below the FOPL threshold (28.9% vs 25.8%; 3.0 percentage points; 95% CI, 0.5 to 5.6).

### Product Type, Sensitivity, and Moderation Analyses

The child-directed NSS warning reduced the selection of NSS-containing foods (8.7% vs 11.9%; −3.2 percentage points; 95% CI, −5.3 to −1.1; *P* = .003) but not of NSS-containing beverages (24.7% vs 24.9%; −0.3 percentage points; 95% CI, −5.3 to 4.7; *P* = .92; eTable 1 in Supplement 2). Adherence to the shopping list was incomplete: for 566 participants (43.3%; similar across arms), fewer than half of selected products matched the list, often because participants also selected staples such as fruit, eggs, and meat. Among participants who adhered to the list, the reduction in NSS-containing product selection with the child-directed NSS warning was larger (18.4% vs 22.7%; −4.4 percentage points; 95% CI, −7.5 to −1.2; *P* = .006). In the remaining sensitivity analyses, conclusions were unchanged (eTable 2 in Supplement 2). There was no evidence of moderation (eTable 3 in Supplement 2); the interaction between arm and education for NSS-containing products was not statistically significant (*P* = .06).

## Discussion

In this randomized clinical trial of 1307 parents shopping for their children in a simulated online grocery store in Brazil, NSS FOPLs did not change the selection of unsweetened or low–added-sugar products. A warning stating “contains sweeteners, not recommended for children” reduced the selection of NSS-containing products by 2.6 percentage points (17% relative reduction), mainly solid foods.

Parents who avoided NSS-labeled products appear to have chosen products with added sugars below the FOPL threshold, which, except for granola and cereal bars, counted neither toward the primary outcome nor as high in added sugars. Most products in the shopping-list categories contain some added sugar, offering few opportunities for parents to choose unsweetened options. NSS FOPLs also did not lead parents to select more products high in added sugars, an unintended effect raised as a possible risk of NSS disclosures, consistent with evidence from Chile and Australia.^15,16^

The reduction in the selection of NSS-containing products in this study was smaller than in a recent trial among Chilean parents, in which NSS labels reduced the selection of NSS-containing products by 22 to 35 percentage points.^16^ That trial used a choice task with few products, which focuses attention on the labeled attribute, whereas our store presented a full assortment with prices, a budget, and an existing nutrient FOPL. The NSS disclosure may also have been less noticeable than in Chile because each disclosure followed its country’s FOPL design, and Brazil’s magnifying glass is less salient than Chile’s black octagon. In addition, only 15% of products selected in the control arm contained NSS, and, in an exploratory analysis, the effect was larger among participants who adhered to the shopping list. Low attention to labels in naturalistic settings has also been documented for other labels.^26^ Despite the smaller magnitude, the direction of the effect is consistent with previous online and laboratory experiments,^14–16^ and effects observed in more naturalistic environments may better approximate the population impact of labeling policies.

The effect of the child-directed NSS warning was observed for foods but not for beverages. Parents may already recognize “diet” or “zero” beverages as containing NSS, whereas NSS in yogurts, cereal bars, and cereals may be less evident.^12^ The explicit statement that NSS are not recommended for children may have increased salience, consistent with Brazilian and US parents’ preferences for messages that signal unsuitability for children^11,12^ and with stronger effects of child-directed warnings on perceptions in Chile.^16^ However, the direct comparison between the 2 NSS FOPL formats was not statistically significant.

These findings are relevant to Brazil’s ongoing revision of its FOPL policy.^5^ NSS consumption has likely increased since the most recent measurement in 2017-2018,^8^ as manufacturers tend to reformulate products to avoid added-sugar FOPLs,^7^ making NSS disclosure more relevant. A child-directed NSS warning could reduce NSS purchases for children without increasing purchases of products high in added sugars, but disclosure alone is unlikely to substantially increase the selection of unsweetened products; complementary measures such as marketing restrictions or fiscal policies may be needed.^27^

### Limitations

Selections were made in a simulated store without real purchases, after a single exposure to NSS FOPLs, and with FOPLs displayed below the product image; however, the store reproduced the assortment, prices, images, and existing nutrient FOPL of a major Brazilian online retailer, and 89% of participants reported that their selections were similar to their usual purchases for their child. One-quarter of randomized participants did not complete the shopping task, although the percentage did not differ significantly across arms, and weighting for noncompletion did not change the results. Secondary and moderation analyses involved multiple comparisons, and moderators from the post-shopping survey were measured after exposure to the FOPLs and could have been influenced by the intervention; NSS consumption was also self-reported, and participants may not know which products contain NSS. The sample was recruited from an online panel and had higher educational attainment than the Brazilian population, which may limit generalizability to parents with lower education. Outcomes were parents’ selections, not children’s consumption.

## Conclusions

In this randomized clinical trial, NSS FOPLs did not increase Brazilian parents’ selection of unsweetened or low–added-sugar products for their children, but, in secondary analyses, a warning stating that NSS are not recommended for children reduced the selection of NSS-containing products, particularly foods, without increasing the selection of products high in added sugars. These findings warrant further evaluation of a child-directed NSS warning, including with repeated exposure and actual purchases, as Brazil revises its FOPL regulation.

## Author Contributions

Dr Grilo had full access to all of the data in the study and takes responsibility for the integrity of the data and the accuracy of the data analysis. Concept and design: Grilo, Taillie, Eberle, Dietz, Colón-Ramos, Headrick, Duran, Sylvetsky. Acquisition, analysis, or interpretation of data: Grilo, Prestemon, Taillie, Dietz, Colón-Ramos, Headrick, D’Angelo Campos, Duran, Sylvetsky. Drafting of the manuscript: Grilo. Critical review of the manuscript for important intellectual content: All authors. Statistical analysis: Grilo. Obtained funding: Grilo, Taillie, Duran, Sylvetsky. Administrative, technical, or material support: Prestemon, Taillie, Eberle, Sylvetsky. Supervision: Sylvetsky.

## Conflict of Interest Disclosures

None reported.

## Funding/Support

This work was supported by Bloomberg Philanthropies through a subaward granted by the University of North Carolina at Chapel Hill Global Food Research Program to the Center for Epidemiological Studies in Nutrition and Health (NUPENS) at the University of São Paulo (grant 5124178).

## Role of the Funder/Sponsor

The funder had no role in the design and conduct of the study; collection, management, analysis, and interpretation of the data; preparation, review, or approval of the manuscript; and decision to submit the manuscript for publication.

## Meeting Presentation

This study was presented in part at ObesityWeek 2026; November 14-17, 2026; Washington, DC.

## Use of Artificial Intelligence

Claude Opus 5.5 (Anthropic) was used to assist with grammatical corrections and improvements to the clarity and readability of the manuscript. The authors reviewed all suggested edits and take full responsibility for the final content.

## Data Sharing Statement

Deidentified participant data will be deposited in the University of Campinas research data repository (REDU), as stated in the consent form approved by the ethics committee. The data dictionary and analysis code will be available from the corresponding author on request.

## Notes

### Competing Interest Statement

The authors have declared no competing interest.

### Clinical Trial

NCT07249008

### Author Declarations

Research Ethics Committee of the University of Campinas gave ethical approval for this work (CAAE 82390824.0.0000.5404). Institutional Review Board of the George Washington University waived ethical approval for this work (determined exempt; NCR246060).

