## Supplemental Material 1 for "Non-Sugar Sweetener Front-of-Package Labels and Parents’ Food and Beverage Selections for Children: A Randomized Clinical Trial"

#### Contents


1. Summary of changes
2. Statistical analysis plan (May 14, 2025)
3. Trial registration record (ClinicalTrials.gov, September 15, 2025)


#### 1. Summary of changes

| Item | Statistical analysis plan (May 14, 2025) | Registration (September 15, 2025) | As conducted |
| --- | --- | --- | --- |
| Target sample size | 2400 (provisional; to be set after a pilot) | 1068 | 1831 randomized; 1307 analyzed |
| Parent age | 20 to 59 years | 20 years or older | 20 years or older |
| Child age | 2 to 11 years | 2 to 12 years | 2 to 11 years |
| Share of household grocery shopping | Not specified | More than half | At least half |
| Added-sugar threshold (granola and cereal bars; secondary outcome) | 10 g per 100 g | 10 g per 100 g | 15 g per 100 g (Brazilian regulatory threshold) |
| Secondary outcomes | Products containing NSS and high in added sugars | Same as analysis plan | Same, plus its 2 components (containing NSS; high in added sugars) |
| Covariate adjustment | Unadjusted | Not specified | Unadjusted; adjusted model as post hoc sensitivity analysis |

Reasons for the changes are given in the Methods (Statistical Analysis). NSS indicates non-sugar sweeteners.

### Online Store Experiment for Testing Non-Sugar Sweeteners Front-of-Package Label in Brazil

**Hypotheses and Analytic Plan**

**Version Date: 05/14/2025**

#### <u>Hypotheses</u>

The purpose of this study is to assess the impact of non-sugar sweeteners (NSS) front-of-package labels (FOPL) on Brazilian parents’ food and beverage selections for their children. The study includes three arms: 1. no NSS FOPL control group, a group exposed to a NSS FOPL modeled after the Mexican warning label for NSS, and a group exposed to a NSS FOPL using the magnifying glass symbol currently implemented in Brazil for nutrients of public health concern. Participants will be instructed to select products for their child, including one yogurt, three beverages (for breakfast, lunch, and dinner), one granola, and one cereal bar.

*Primary Outcome*
The primary outcome is the selection of products that do not contain NSS or added sugars, or that contain added sugars below the FOPL threshold (i.e., less than 10 g per 100 g) for granola and cereal bars.

We hypothesize that:

1. Compared to the control, the presence of a NSS FOPL, in addition to the FOPL for added sugar already implemented in Brazil, will increase the percentage of unsweetened/ low in sugar products selected.

*Secondary Outcome*
The secondary outcomes are the selection of products containing both NSS and are high in added sugars, defined as those displaying the FOPL for added sugars (i.e., more than 7.5 g per 100 ml for liquids, and more than 10 g per 100 g for foods).

We hypothesize that:

1. Compared to the control, the presence of a NSS FOPL will reduce the percentage of products selected that contain NSS.
2. Compared to the control and the NSS magnifying glass FOPL, the Mexico-based NSS FOPL will lead to the greatest reductions in the percentage of products selected that contain NSS.

#### <u>STATISTICAL CONSIDERATIONS</u>

##### Statistical Methods

The study is a randomized controlled trial testing the efects of two NSS FOPL systems on parents’ food and beverage selections, compared with a no-NNS FOPL control. The effects of the two NSS FOPL systems on parents’ food and beverage selections will also be compared with each other.
We will report unadjusted values for primary and secondary outcomes.
We will use a two-sided critical alpha of 0.05 to conduct all statistical tests. Primary analyses will be intent-to-treat, including all eligible participants with non-missing data for the outcome being analyzed.

The analysis will involve calculating the percentages of the selected products that are (1) unsweetened or not high in added sugars (for granola and protein bars), (2) high in added sugars, and (3) contain NSS, across the three study arms, overall and by food category.

To assess the impact of the experimental condition on product selection, we will run separate binary logistic regression models for the selection of products unsweetened or not high in added sugars (for granola and protein bars), products high in added sugars, and products containing NSS. The primary focus will be on calculating predicted probabilities rather than reporting raw odds ratios, as predicted probabilities provide a more interpretable measure of the likelihood of selecting each product type across the study arms. We will use the margins command in Stata post-estimation to generate pairwise comparisons between the study arms. The independent variable will be group assignment (arm), and the model will be adjusted for relevant covariates if that differ significantly between arms.

We plan to conduct exploratory moderation analyses to examine whether the effects of a NSS FOPL vary based on sociodemographic and behavior characteristics such as age, gender, education, race, BMI, having diabetes and consumption of NSS. For all analyses, all pairwise comparisons of means will be examined for all outcomes. We will consider a result statistically significant at $p<0.05$.

Analyses will be performed with Stata/MP 18.0.

#### Sensitivity Analyses

We will describe dropout (defined as entering the store but not completing the purchasing task) by study arm. If differential dropout is identified, we will consider sensitivity analyses to handle missing outcome data, such as inverse probability weighting. We will compare the main effects to the primary results if warranted, based on the number of participants excluded from a moderation analysis due to missing demographic data.

#### Sample Size and Power

The planned sample size is 2,400 participants. We plan to parents of children aged 2 to 11 years, with a quota for education (elementary, high school, higher education) and region of residence in Brazil (North/Northeast, Center-West/South/Southeast). To be eligible, parents must be adults aged 20 to 59 years. Recruitment will be through a convenience sample from the Cint Market Research survey panel, a market research company with over 8,000,000 Brazilian panelists. Interested participants identified by Cint will be directed to an eligibility survey in the Qualtrics survey platform.

To determine the specific sample size for the proposed NSS experiment, we will conduct a pilot study. Consistent with a prior study using Mercado Saruê for a similar experiment (94), we will recruit a small sample of participants (approximately 300 participants) and conduct a pilot. This will allow us to calculate the effect size, which is the difference in intention to purchase NSS-containing products between the control and intervention groups, as well as the variability, measured by the standard deviation of the outcome variable within each group. We will also ask pilot participants to complete a brief exit survey, which will ask about the clarity of the instructions and acceptability of the task and product options and inform any modifications needed before beginning the larger experiment.

#### Outliers and Exclusions

We will examine detailed summary statistics on each continuous outcome and exclude observations with unrealistically high values (e.g., in the top 2% of values). We will also conduct sensitivity analyses excluding individuals who are in the lowest two percentiles of the expenditures, those who complete the study unusually quickly (e.g., based on the distribution of time to completion of ascertained during a soft launch of the study), and individuals who are non-compliant with the shopping instructions (<50% of products selected comply with the shopping list).

### ClinicalTrials.gov Protocol Registration and Results System (PRS) Receipt

Release Date: September 15, 2025

**ClinicalTrials.gov ID: [Not yet assigned]**

#### Study Identification

| | |
|---|---|
| Unique Protocol ID: | FWA00005945 |
| Brief Title: | NSS Grocery Store Brazil |
| Official Title: | Effects of a Non-sugar Sweetener Label on Parents' Selection of Foods and Beverages in Brazil: a Randomized Clinical Trial. |
| Secondary IDs: | |

#### Study Status

| | |
|---|---|
| Record Verification: | September 2025 |
| Overall Status: | Not yet recruiting |
| Study Start: | October 1, 2025 [Anticipated] |
| Primary Completion: | November 30, 2025 [Anticipated] |
| Study Completion: | January 30, 2026 [Anticipated] |

#### Sponsor/Collaborators

| | |
|---|---|
| Sponsor: | George Washington University |
| Responsible Party: | Principal Investigator<br>Investigator: Allison Sylvetsky (Meni) [ASMeni]<br>Official Title: PhD<br>Affiliation: George Washington University |
| Collaborators: | |

#### Oversight

| | |
|---|---|
| U.S. FDA-regulated Drug: | No |
| U.S. FDA-regulated Device: | No |
| U.S. FDA IND/IDE: | No |
| Human Subjects Review: | Board Status: Approved<br>Approval Number: IRB# NCR246060<br>Board Name: The George Washington University Committee on Human Research, Institutional Review Board (IRB), FWA00005945<br>Board Affiliation:<br>Phone:<br>Email:<br>Address: |

Data Monitoring:

#### Study Description

Brief Summary: The purpose of this study is to assess the impact of non-sugar sweeteners (NSS) front-of-package labels (FOPL) on Brazilian parents’ food and beverage selections for their children. The study includes three arms: 1. no NSS FOPL control group, 2. a group exposed to a NSS FOPL modeled after the Mexican warning label for NSS, and 3. a group exposed to a NSS FOPL using the magnifying glass symbol currently implemented in Brazil for nutrients of public health concern. Participants will be instructed to select products for their child, including one yogurt, three beverages (for breakfast, lunch, and dinner), one granola, and one cereal bar.

Detailed Description:

#### Conditions

Conditions: Control Group<br>Non-sugar Sweetener Front-of-package Label Modeled Based on the Mexican Label<br>Non-sugar Sweetener Front-of-package Label Modeled Based on the Brazilian Label

Keywords:

#### Study Design

Study Type: Interventional

Primary Purpose: Other

Study Phase: N/A

Interventional Study Model: Parallel Assignment

Number of Arms: 3

Masking: None (Open Label)

Allocation: Randomized

Enrollment: 1068 [Anticipated]

#### Arms and Interventions

| Arms | Assigned Interventions |
| --- | --- |
| No Intervention: Arm 1<br>Participants view the online store without any non-sugar sweetener front-of-package label | |
| Experimental: Arm 2<br>Participants view the online store with the Mexican-style non-sugar sweetener front-of-package label on eligible products | Arm 2<br>Participants view the online store with the Mexican-style non-sugar sweetener front-of-package label on eligible products |
| Experimental: Arm 3<br>Participants view the online store with the magnifying glass non-sugar sweetener front-of-package label like the one used in Brazil | Arm 3<br>Participants view the online store with the magnifying glass non-sugar sweetener front-of-package label like the one used in Brazil |

### Outcome Measures

Primary Outcome Measure:

1. Selection of products that do not contain NSS or added sugars, or that contain added sugars below the FOPL threshold (i.e., less than 10 g per 100 g) for granola and cereal bars.

   We hypothesize that:

   Compared to the control, the presence of a NSS FOPL, in addition to the FOPL for added sugar already implemented in Brazil, will increase the percentage of unsweetened/ low in sugar products selected.

   [Time Frame: During the grocery store experiment]

Secondary Outcome Measure:

2. Selection of products containing both NSS and are high in added sugars, defined as those displaying the FOPL for added sugars (i.e., more than 7.5 g per 100 ml for liquids, and more than 10 g per 100 g for foods).

   We hypothesize that:

   Compared to the control, the presence of a NSS FOPL will reduce the percentage of products selected that contain NSS.

   Compared to the control and the NSS magnifying glass FOPL, the Mexico-based NSS FOPL will lead to the greatest reductions in the percentage of products selected that contain NSS.

   [Time Frame: During the grocery store experiment]

### Eligibility

| | |
|---|---|
| Minimum Age: | 20 Years |
| Maximum Age: | |
| Sex: | All |
| Gender Based: | No |
| Accepts Healthy Volunteers: | Yes |
| Criteria: | Eligible participants will be adults aged 20 years or older, living in Brazil, who are parents or guardians of children between 2 and 12 years old and who are primarily responsible for the household grocery shopping (more than 50%). Recruitment will occur nationwide through an online panel, with quotas for education, race, and geographic distribution to approximate the national profile. Individuals will be excluded if they are not a parent or guardian of a child aged 2–12 years, are younger than 20 years, are not primarily responsible for more than half of the household grocery shopping, are unable to read or understand Portuguese, or do not provide informed consent. |

### Contacts/Locations

| | |
|---|---|
| Central Contact Person: | Allison C Sylvetsky, PhD<br>Telephone: +1 202-994-9412<br>Email: asylvets@email.gwu.edu |
| Central Contact Backup: | Mariana Fagundes Grilo, MHP<br>Email: marianafg@gwu.edu |
| Study Officials: | |
| Locations: | |

#### IPDSharing

Plan to Share IPD: No

#### References

Citations:

Links:

Available IPD/Information:

---

U.S. National Library of Medicine | U.S. National Institutes of Health | U.S. Department of Health & Human Services
