## Supplemental Material 2 for "Non-Sugar Sweetener Front-of-Package Labels and Parents’ Food and Beverage Selections for Children: A Randomized Clinical Trial"

### Supplement 2


eTable 1. Predicted Percentage of Products Selected by Study Arm, by Product Type
eTable 2. Sensitivity Analyses: Percentage-Point Differences Compared With Control
eTable 3. *P* Values for Interaction Between Study Arm and Participant Characteristics

### eTable 1. Predicted Percentage of Products Selected by Study Arm, by Product Type

| Outcome | Control, % (95% CI) | Child-directed NSS warning, % (95% CI) | NSS disclosure label, % (95% CI) | Child-directed vs control, pp (95% CI) | Disclosure vs control, pp (95% CI) | Child-directed vs disclosure, pp (95% CI) |
| --- | --- | --- | --- | --- | --- | --- |
| **Foods (1303 participants; 5694 products)** | | | | | | |
| Unsweetened or low in added sugar | 37.3 (34.5-40.0) | 38.3 (35.5-41.2) | 38.1 (35.2-41.0) | 1.1 (−2.9 to 5.0)<br>*P = .60* | 0.9 (−3.1 to 4.8)<br>*P = .67* | 0.2 (−3.9 to 4.3)<br>*P = .92* |
| Contains NSS and high in added sugar | 0.5 (0.2-0.8) | 0.3 (0.0-0.5) | 0.6 (0.2-0.9) | −0.2 (−0.6 to 0.2)<br>*P = .32* | 0.1 (−0.3 to 0.6)<br>*P = .63* | −0.3 (−0.7 to 0.1)<br>*P = .15* |
| Contains NSS | 11.9 (10.3-13.5) | 8.7 (7.3-10.1) | 10.4 (8.9-11.9) | −3.2 (−5.3 to −1.1)<br>*P = .003* | −1.5 (−3.7 to 0.7)<br>*P = .18* | −1.7 (−3.7 to 0.4)<br>*P = .11* |
| High in added sugar | 24.1 (22.0-26.2) | 23.4 (21.1-25.7) | 25.4 (23.1-27.7) | −0.7 (−3.8 to 2.4)<br>*P = .66* | 1.3 (−1.8 to 4.4)<br>*P = .40* | −2.0 (−5.3 to 1.2)<br>*P = .22* |
| **Beverages (891 participants; 1775 products)** | | | | | | |
| Unsweetened or low in added sugar | 44.2 (40.0-48.4) | 41.9 (37.5-46.3) | 43.8 (39.5-48.2) | −2.3 (−8.4 to 3.8)<br>*P = .46* | −0.3 (−6.4 to 5.7)<br>*P = .92* | −2.0 (−8.2 to 4.3)<br>*P = .54* |
| Contains NSS and high in added sugar | 10.7 (8.2-13.2) | 8.6 (6.3-10.9) | 9.2 (6.9-11.5) | −2.1 (−5.5 to 1.4)<br>*P = .24* | −1.5 (−4.9 to 1.9)<br>*P = .39* | −0.6 (−3.9 to 2.7)<br>*P = .74* |
| Contains NSS | 24.9 (21.4-28.4) | 24.7 (21.1-28.2) | 21.8 (18.3-25.4) | −0.3 (−5.3 to 4.7)<br>*P = .92* | −3.1 (−8.1 to 1.9)<br>*P = .23* | 2.8 (−2.2 to 7.9)<br>*P = .27* |
| High in added sugar | 31.6 (27.7-35.4) | 31.7 (27.6-35.9) | 32.8 (28.5-37.0) | 0.2 (−5.5 to 5.9)<br>*P = .95* | 1.2 (−4.5 to 6.9)<br>*P = .68* | −1.0 (−6.9 to 4.9)<br>*P = .73* |

Data are from product-level logistic regression models with study arm as the independent variable and standard errors clustered by participant; values are predicted percentages of selected products meeting each outcome definition. Unsweetened or low in added sugar indicates products without NSS or added sugars or, for granola and cereal bars, without NSS and below the added-sugar FOPL threshold. Analyses by product type were post hoc. Abbreviations: FOPL, front-of-package label; NSS, non-sugar sweeteners; pp, percentage points.

### eTable 2. Sensitivity Analyses: Percentage-Point Differences Compared With Control

| Analysis / outcome | Participants / products | Child-directed vs control,<br>pp (95% CI) | *P* value | Disclosure vs control,<br>pp (95% CI) | *P* value |
|---|---|---|---|---|---|
| **Excluding the fastest 2% of shoppers** | | | | | |
| Unsweetened or low in added sugar | 1281 / 7346 | 0.7 (−2.7 to 4.2) | .67 | 0.3 (−3.2 to 3.8) | .88 |
| Contains NSS and high in added sugar | 1281 / 7346 | −0.6 (−1.6 to 0.3) | .17 | −0.4 (−1.3 to 0.5) | .41 |
| Contains NSS | 1281 / 7346 | −2.4 (−4.7 to −0.1) | .04 | −2.1 (−4.4 to 0.2) | .07 |
| High in added sugar | 1281 / 7346 | −0.9 (−3.7 to 1.9) | .54 | 1.4 (−1.5 to 4.3) | .34 |
| **Excluding the 2% with the lowest basket cost** | | | | | |
| Unsweetened or low in added sugar | 1284 / 7350 | 0.4 (−3.1 to 3.8) | .84 | 0.6 (−2.9 to 4.1) | .74 |
| Contains NSS and high in added sugar | 1284 / 7350 | −0.7 (−1.6 to 0.2) | .15 | −0.4 (−1.3 to 0.5) | .37 |
| Contains NSS | 1284 / 7350 | −2.5 (−4.7 to −0.2) | .03 | −2.1 (−4.4 to 0.2) | .07 |
| High in added sugar | 1284 / 7350 | −0.7 (−3.5 to 2.1) | .63 | 1.1 (−1.7 to 4.0) | .44 |
| **Excluding participants with <50% of products matching the shopping list** | | | | | |
| Unsweetened or low in added sugar | 741 / 4307 | 2.6 (−1.4 to 6.6) | .20 | 0.5 (−3.3 to 4.4) | .79 |
| Contains NSS and high in added sugar | 741 / 4307 | −0.6 (−2.0 to 0.8) | .39 | 0.0 (−1.4 to 1.5) | .95 |
| Contains NSS | 741 / 4307 | −4.4 (−7.5 to −1.2) | .006 | −2.5 (−5.7 to 0.7) | .13 |
| High in added sugar | 741 / 4307 | −1.7 (−5.3 to 1.8) | .34 | 0.6 (−3.0 to 4.2) | .74 |
| **Adjusted for parent age, sex, race, education, and region (post hoc)** | | | | | |
| Unsweetened or low in added sugar | 1306 / 7463 | 0.8 (−2.6 to 4.3) | .63 | 0.5 (−3.0 to 3.9) | .78 |
| Contains NSS and high in added sugar | 1306 / 7463 | −0.7 (−1.6 to 0.2) | .15 | −0.3 (−1.2 to 0.6) | .54 |
| Contains NSS | 1306 / 7463 | −2.8 (−5.0 to −0.5) | .01 | −1.8 (−4.1 to 0.4) | .11 |
| High in added sugar | 1306 / 7463 | −0.9 (−3.8 to 1.9) | .52 | 1.1 (−1.7 to 3.9) | .44 |
| **Participants doing more than half of the grocery shopping (post hoc)** | | | | | |
| Unsweetened or low in added sugar | 1113 / 6361 | 0.3 (−3.4 to 4.1) | .86 | 0.7 (−3.1 to 4.4) | .72 |
| Contains NSS and high in added sugar | 1113 / 6361 | −0.7 (−1.6 to 0.3) | .19 | −0.4 (−1.4 to 0.6) | .41 |
| Contains NSS | 1113 / 6361 | −2.9 (−5.4 to −0.5) | .02 | −2.2 (−4.7 to 0.3) | .08 |
| High in added sugar | 1113 / 6361 | −0.6 (−3.7 to 2.4) | .69 | 0.7 (−2.4 to 3.8) | .65 |

| Analysis / outcome | Participants / products | Child-directed vs control,<br>pp (95% CI) | *P* value | Disclosure vs control,<br>pp (95% CI) | *P* value |
| --- | --- | --- | --- | --- | --- |
| **Products matching the shopping list only (post hoc)** | | | | | |
| Unsweetened or low in added sugar | 1094 / 4345 | 2.4 (−1.3 to 6.2) | .21 | 0.6 (−3.0 to 4.3) | .73 |
| Contains NSS and high in added sugar | 1094 / 4345 | −1.1 (−2.6 to 0.4) | .15 | −0.5 (−2.0 to 1.0) | .54 |
| Contains NSS | 1094 / 4345 | −4.2 (−7.4 to −1.1) | .008 | −2.8 (−5.9 to 0.4) | .08 |
| High in added sugar | 1094 / 4345 | −1.4 (−4.9 to 2.0) | .42 | 0.1 (−3.5 to 3.6) | .97 |
| **Weighted for noncompletion (inverse probability weights; post hoc)** | | | | | |
| Unsweetened or low in added sugar | 1307 / 7469 | 0.3 (−3.2 to 3.8) | .88 | 0.5 (−3.0 to 4.0) | .78 |
| Contains NSS and high in added sugar | 1307 / 7469 | −0.7 (−1.7 to 0.2) | .12 | −0.4 (−1.4 to 0.5) | .36 |
| Contains NSS | 1307 / 7469 | −2.6 (−4.9 to −0.4) | .02 | −2.0 (−4.2 to 0.3) | .09 |
| High in added sugar | 1307 / 7469 | −0.7 (−3.5 to 2.2) | .64 | 1.2 (−1.7 to 4.1) | .41 |

Data are from product-level logistic regression models with study arm as the independent variable and standard errors clustered by participant. The first 3 analyses were prespecified. The adjusted model reports marginally standardized differences. Inverse probability weights were the inverse of the predicted probability of completing the shopping task, estimated among 1749 eligible randomized participants from a logistic model including study arm, parent age, sex, race, education, and region, and interactions of each characteristic with arm. Outcomes are defined in the eTable 1 footnote. Abbreviations: NSS, non-sugar sweeteners; pp, percentage points.

### eTable 3. *P* Values for Interaction Between Study Arm and Participant Characteristics

| Characteristic | Participants / products | Unsweetened or low in added sugar | Contains NSS and high in added sugar | Contains NSS | High in added sugar |
| --- | --- | --- | --- | --- | --- |
| Parent age | 1307 / 7469 | .96 | .57 | .56 | .52 |
| Parent sex | 1303 / 7446 | .78 | .65 | .92 | .32 |
| Race | 1285 / 7347 | .92 | .45 | .56 | .85 |
| Parent education | 1307 / 7469 | .24 | .10 | .06 | .50 |
| Body mass index category | 1296 / 7409 | .12 | .99[a] | .35 | .22 |
| Parent diabetes | 1298 / 7418 | .95 | .99 | .76 | .92 |
| Trying to lose weight (post hoc) | 1299 / 7424 | .79 | .38 | .33 | .68 |
| Parent weekly NSS consumption | 1299 / 7424 | .19 | .78 | .78 | .48 |

Values are *P* values from Wald tests of the interaction between study arm and each characteristic in product-level logistic regression models with standard errors clustered by participant. Outcomes are defined in the eTable 1 footnote. Sample sizes vary because of missing data; nonbinary participants and participants in the combined Asian and Indigenous category were not included in the sex and race models, respectively, because of small numbers. Analyses were exploratory, without adjustment for multiple comparisons. Abbreviation: NSS, non-sugar sweeteners. [a]Estimated in 1285 participants (7351 products) because no product met the outcome in one arm among participants with underweight.
